# GROWTH AND NEURODEVELOPMENTAL DELAYS AMONG SMALL-FOR-GESTATIONAL AGE NEONATAL INTENSIVE CARE UNIT GRADUATES AT WOMEN AND NEWBORN-UNIVERSITY TEACHING HOSPITALS, LUSAKA, ZAMBIA

**DOI:** 10.64898/2026.12.28.26371651

**Authors:** Ogah Adenike, Bupe Mulenga

## Abstract

**Background:** Small-for-gestational-age (SGA) status remains a significant contributor to neonatal morbidity and mortality, especially in low-resource settings. Although neonatal care has advanced, evidence on growth and neurodevelopment after discharge among these vulnerable infants in Zambia remains limited. This study assessed the prevalence and determinants of growth and neurodevelopment outcomes at six weeks after discharge among SGA infants from the Women and Newborn Hospital Neonatal Intensive Care Unit (WNH-NICU) in Lusaka.

**Methods:** An analytical cross-sectional study enrolled 191 infants. Neonatal information was obtained through retrospective review of medical records. At the clinic visit six weeks after discharge, growth was evaluated with the PediTool 2025 Fenton Growth Calculator, and neurodevelopment was assessed using the Hammersmith Neonatal Neurological Examination chart. Data were analysed in SPSS version 26. Binary and multivariable logistic regression analyses were used to identify independent predictors of growth and neurodevelopmental delay.

**Results:** The mean gestational age at birth was 32 weeks (SD 3.18; range 24–39 weeks), and the mean birthweight was 1.55 kg (SD 0.44; range 500–2700 g). Cesarean delivery occurred in 57.6% of cases (110/191). At birth, 47.1% (90/191) of infants were classified as small-for-gestational age (SGA), while 7.9% (15/191) were large-for-gestational-age (LGA). Four deliveries (2.1%) occurred at home; notably, all four infants were appropriate-for-gestational age. There were 94 boys (49.2%). The median hospital stay was 14 days (IQR 7–21). Of the 49 mothers (25.7%) with a chronic medical condition during pregnancy, 46 (93.9%) had hypertension, two (4.1%) had tuberculosis, and one (2%) had both hypertension and tuberculosis. Maternal HIV prevalence was 18.9% (36 mothers).

Overall, among the 191 infants studied, 97 (50.8%) were underweight, 69 (36.1%) were stunted, 4 (2.1%) were wasted, and 20 (10.5%) had slow head circumference growth. At the six-week post-discharge clinic visit, 140 infants (73.3%) were exclusively breastfed (EBF). Statistically significant findings at this visit showed that infants born SGA were more likely than those born appropriate-for-gestational age (AGA) or LGA to be stunted (52.2%; p<0.001; OR 4.37; 95% CI 1.15, 16.67), have slow head circumference growth (16.7%; p=0.032; OR 2.80; 95% CI 0.34, 22.73), be underweight (76.7%; p<0.001; OR 45.45; 95% CI 5.71, 333.33), or be wasted (3.3%). SGA infants were also least likely to be exclusively breastfed at six weeks post-discharge (EBF prevalence 64%; p=0.028; OR 0.66; 95% CI 0.19, 2.24). Underweight infants were also more likely to have experienced seizures during hospitalization (80% [12/15]; p=0.018; OR 4.28; 95% CI [1.17, 15.70]), to have had a longer hospital stay (p=0.039; mean 18.4 days, SD 11.2), particularly among LGA infants, and to have had HIV-positive mothers (63.9% [23/36]; p=0.087; OR 1.91; 95% CI [0.90, 4.05]). A higher proportion of LGA infants also had suboptimal orientation and behavioral scores (26.7%), compared with 4.7% of AGA infants and 8.0% of SGA infants.

**Conclusion:** These findings highlight the considerable burden of growth and neurodevelopmental delays among SGA infants after NICU discharge. They also emphasize the urgent need for structured follow-up care, early screening, and targeted interventions to support healthy growth and development, while improving long-term survival and quality of life for high-risk infants in resource-limited settings. The high prevalence of underweight and stunting supports strengthening post-discharge services through routine measurement of weight, length, and head circumference, coupled with feeding assessment and timely referral when growth faltering is detected. Infants born small for gestational age were less likely to be exclusively breastfed. Seizures during hospitalization and longer hospital stays were also associated with underweight, highlighting the importance of considering neonatal illness when planning follow-up. Suboptimal orientation and behavioral scores were observed among infants across all birth-size categories, underscoring the need to extend developmental surveillance beyond the SGA infants and the immediate neonatal period.

## Introduction

SGA, as defined by the World Health Organization (1995), refers to newborns who are smaller than expected for their gestational age. It is most commonly defined as a birth weight below the 10th percentile for gestational age^1^. SGA is an important indicator of newborn health and a major contributor to neonatal morbidity and mortality. It is a global public health concern, particularly in settings where preterm birth, maternal undernutrition, infections, and limited access to comprehensive maternal and newborn care remain significant challenges.^2^ SGA can reflect normal constitutional smallness or fetal growth restriction (FGR) caused by placental, maternal, or fetal factors.^3^ These distinct pathways involve different risks, so gestational age and the circumstances of birth are essential when interpreting an infant’s subsequent growth and development. While advances in neonatal intensive care have increased survival among small and medically vulnerable newborns, survival does not necessarily mean that a child will grow and develop without difficulties.^4^ Some children experience poor postnatal growth, delays in motor, language, cognitive, or social-emotional development, as well as other health challenges.

The period following discharge from the NICU is critical. Growth and neurodevelopment following discharge are influenced by several factors, including gestational age, birth weight, neonatal complications, nutrition, post-discharge illness, and the social and family environment.^5^ Infants born SGA may have greater nutritional requirements and be susceptible to feeding difficulties, recurrent illness, and insufficient weight gain. Early identification of growth faltering and developmental difficulties can facilitate timely referral and intervention, potentially improving children’s quality of life.^6,7^ However, assessment must continue beyond the neonatal period and use appropriate measures, while taking into account the infants’ clinical and family circumstances. On its own, weight tracking (as currently practiced) may not fully depict growth; length and head circumference measurements can offer further insights into physical and brain development.^8^ Reviewing growth measurements over time in relation to age and birth history can help determine which infants might need further assessment or support.^9^

Abilities like movement, communication, cognition, and social interaction develop progressively over time, a process referred to as neurodevelopment, as Infante (2024)^10^ describes. According to Yumi (2021),^11^ developmental outcomes for SGA infants may be influenced by factors such as prematurity, fetal growth restriction, neonatal complications, and post-discharge care and stimulation. Malak (2024)^12^ highlights that structured assessment at follow-up is crucial since developmental difficulties may not be apparent during the newborn period. Furthermore, as Hyun et al. (2023)^13^ suggest, screening and assessment can identify concerns but should be followed by more comprehensive evaluation in context.

Families often struggle with the follow-up care for NICU graduates, dealing with issues like travel costs, distance, other responsibilities, and limited access to developmental services, as highlighted by Harizopoulou et al in 2026.^14^ Detection of growth and developmental concerns can be affected by health-service factors like the presence of trained staff, the use of standardized assessment tools, and the implementation of consistent follow-up protocols. According to Gondwe et al in 2022, local data can clarify the extent of these concerns and identify avenues for improving care.^15^

Southern Africa utilizes parent-held child health booklets paired with standardized WHO growth charts and culturally adapted screening tools for growth and neurodevelopmental assessments. Ramdin et al (2022)^16^ assessed 292 infants, making up 40.4% of the 723 ELBW infants who were admitted and survived to hospital discharge. 29.1% of the 292 individuals, specifically 85, attended the neonatal follow-up clinic. With a mean birth weight of 857.7 g (95% CI: 838.2– 877.2), the infants had a gestational age of 27.5 weeks (95% CI 27.1–27.9). The infants did not experience any major complications related to prematurity. The Bayley-III assessment was performed on 76 out of the 85 infants (89.4%) at a mean corrected age of 17.21 months (95% CI: 16.2–18.3). The study found that all mean composite scores for cognition, language, and motor were within the normal range, with 28 (36.8%) infants considered “at risk” for neurodevelopment. Unfortunately, in many LMICs such as those in Sub-Saharan Africa and Asia, there is no structured post-discharge hospital follow-up, leading to infants experiencing high mortality rates, permanent adverse neurodevelopmental effects, and a dismal future quality of life.

To ensure the health, growth, and development of infants discharged from the NICU in Zambia, continuous care is necessary. Evidence specific to Low birth weight (LBW) NICU graduates at Women and Newborn–University Teaching Hospitals in Lusaka exists, but there is no data for SGA to describe their outcomes and inform follow-up services.^17^ In this center, there is no documented evidence of comprehensive follow-up assessment and dedicated support for these NICU graduates. Following up on infants’ growth and developmental status, alongside relevant neonatal and post-discharge characteristics, may help guide priorities and inform service planning. Thus, the present study will assess the growth and neurodevelopment of SGA NICU graduates at this hospital and examine relevant characteristics associated with their outcomes. The findings could offer a local evidence base to improve post-discharge monitoring and referrals for infants who require additional support.

## Methods

### Study Design

A cross-sectional analytical study was conducted to assess growth and neurodevelopmental delays among SGA infants attending the 6 weeks post-NICU discharge clinic.

### Study site

The study was conducted in the NICU, KMC unit and clinic located at University Teaching Hospitals-Women and Newborn Hospital (UTHs-WNH) in Lusaka, Zambia. The hospital serves as a tertiary referral centre and houses the largest neonatal unit in the country, providing specialized care for small and critically sick newborns. This NICU has a daily occupancy rate of over 100 neonates and yearly admissions exceeding 4700. Follow-up assessments were conducted during scheduled post-discharge reviews.

### Study Population

All eligible consecutive admissions and discharges at UTHs-WNH NICU, including the KMC unit, occurring during the study period 6^th^ May to 4^th^ June 2025 were enrolled into the study.

#### Exclusion criteria

All neonates with obvious major congenital anomalies or genetic syndromes likely to affect neurodevelopment were excluded.

#### Sample Size and Sampling Strategy

A total of 191 mother-neonate participants were enrolled for the study after obtaining informed consent verbally.

### The dependent variables

The primary dependent variable was infant weight assessment (normal or underweight) and secondary dependent variable was the neurodevelopmental outcome (optimal or suboptimal) at the 6 weeks post-discharge clinic.

### The independent variables

The biodata of the mother and infant, birth and ward interventions, clinical features such as difficulty in breathing, jaundice, hypothermia, seizures, NICU admission diagnosis, other 6 weeks post-discharge anthropometry (head circumference and length) were documented.

### Data Collection and Management

Eligible infants were identified during their scheduled 6 weeks-post-NICU discharge reviews. The study purpose and procedures were explained to caregivers in their preferred language, and verbal informed consent was obtained before any assessment was conducted.

Retrospective file review was then conducted to collect demographic and clinical information. This information included maternal characteristics, delivery details, neonatal birth measures, diagnoses, complications, and interventions received during hospitalisation.

Following the file review, anthropometric measurements were taken using standardized equipment and techniques: an electronic weighing scale for weight, an infantometer for length, and a non-stretchable tape measure for head circumference. Z-scores, percentiles, and expected weekly weight gain were calculated with the PediTool 2025 Fenton growth calculator (Chou et al., 2020)^1^□ to reduce random error and improve comparability among participants. Birth weight percentile and gestational age were used to classify infants into three groups: small for gestational age (below the 10th percentile), appropriate for gestational age (10th–90th percentile), and large for gestational age (above the 90th percentile).^1^□

Infants’ weight-, length-, and head circumference-for-postmenstrual-age percentiles were calculated and used to classify them as underweight or thriving at the clinic visit. Underweight status was defined using an absolute threshold: an infant was considered underweight if their current weight percentile was below the 2nd centile, irrespective of birthweight.^20^ The Hammersmith Neonatal Neurological Examination (HNNE) score^21^ was used to assess neurodevelopment. This standardised assessment evaluates posture and tone; orientation and behaviour, including alertness, crying, irritability, and consolability; reflexes; limb movements; and abnormal signs, such as tremors and startles. Infants with growth or neurodevelopmental delays were referred to relevant clinical services for further assessment and management. Caregivers received counselling on early brain-stimulating activities, appropriate nutrition, and breastfeeding practices.

### Statistical Analysis Plan

Data were analyzed using SPSS version 26. Frequencies and percentages were used to report infant prevalences of and describe the growth and neurodevelopment findings in the study. Parametric tests (when data was normal in distribution) such as T-test and ANOVA and non-parametric tests (when data was significantly skewed in distribution or too small in size) such as Kruskal Wallis test (for more than 2 groups) and Mann Whitney U test (for 2 groups) were used to assess relationship between the independent and dependent variables. Binary and multivariate logistic regression analysis were used to determine strength of relationship. The reporting in this study were guided by the STROBE guidelines for observational studies.^22^

### Ethical/Regulatory Approvals and Consideration

Ethical approval was obtained from the University of Zambia Biomedical Research Ethics Committee (UNZA 7949/2025), the National Health Research Authority (NHRAR-R-1890/18), and relevant hospital authorities. Verbal informed consent was obtained from each infant’s parent or legal guardian. Confidentiality was maintained by using study identification codes, securely storing data collection materials, and restricting access to electronic datasets through password protection. Infants with abnormal findings were referred for further clinical assessment and management, which ensured that participation did not delay or compromise routine care.

## Results

Overall, 97 (50.8%) of the 191 infants studied were underweight, 36.1% (69/191) were stunted, 2.1% (4/191) were wasted, 10.5% (20/191) had slow head circumference growth; and exclusive breastfeeding rate was 73.3% (140/191) at the 6weeks post-discharge clinic visit. The cesarean section delivery rate was 57.6% (110/191); 47.1% (90/191) infants were SGA, while 7.9% (15/191) were LGA at birth. The overall mean gestational age at birth was 32weeks (sd 3.18), range 24-39weeks; birthweight was 1.55kg (sd 0.44), range 500g to 2700g. There were 4 (2.1) home deliveries and of note, all the 4 home deliveries were in the category of babies, who were born AGA. There were 94 (49.2%) boys. Median duration of hospitalization was 14days (IQR 7, 21).

Among the 49 (25.7%) mothers that had chronic medical illness during pregnancy, 46 (93.9%) had hypertension, 2 (4.1%) had Tuberculosis and 1 (2%) had both hypertension and Tuberculosis. HIV rate among the mothers was 18.9% (36).

**Table 1.** Characteristics of the Mothers and Neonates in the Study (n=191)

|  |  | Frequency | Percent |
|---|---|---|---|
| Birthweight | Extreme Low Birth Weight (≤1kg) | 29 | 15.2 |
|  | Very Low Birth Weight (>1-1.5kg) | 76 | 39.8 |
|  | Low Birth Weight (>1.5<2.5kg) | 81 | 42.4 |
|  | Normal Birth Weight (≥2.5kg) | 4 | 2.1 |
|  | Missing | 1 | 0.5 |
| Gestational age at birth<br>In completed weeks | Extreme Preterm (≤28 weeks) | 23 | 12.0 |
|  | Very Preterm (>28-32weeks) | 80 | 41.9 |
|  | Moderate Preterm (>32-34weeks) | 44 | 23.0 |
|  | Late Preterm (>34-36 weeks) | 28 | 14.7 |
|  | Term (≥37 weeks) | 16 | 8.4 |
| Birthweight-gestational age percentile | Small-for-gestational age (≤10<sup>th</sup> percentile) | 90 | 47.1 |
|  | Appropriate-for-gestational age (>10<sup>th</sup> to 90<sup>th</sup> percentile) | 85 | 44.5 |
|  | Large-for-gestational age (>90<sup>th</sup> percentile) | 15 | 7.9 |
|  | Missing | 1 | 0.5 |
| Current feed at 6 weeks | Breastmilk | 140 | 73.3 |
|  | Formula | 1 | 0.5 |
|  | Both | 49 | 25.7 |
|  | Missing | 1 | 0.5 |
| Weight assessment (percentile) at 6weeks post-discharge | Poor growth (<2 percentile) | 97 | 50.8 |
|  | Normal growth (≥2 percentile) | 94 | 49.2 |
| Head circumference assessment at 6weeks post-discharge | Poor growth (<-2 z-score) | 20 | 10.5 |
|  | Normal growth (≥ -2 z-score) | 171 | 89.5 |
| Length assessment at 6weeks post-discharge | Stunted growth (<-2 z-score) | 69 | 36.1 |
|  | Normal growth (≥ -2 z-score) | 122 | 63.9 |
| Birth Interventions | Resuscitation | 47 | 24.6 |
|  | CPAP/Oxygen | 136 | 71.2 |
|  | Others | 8 | 4.2 |
| Weight/Length z-score at 6 weeks | Wasting | 4 | 2.1 |
|  | Normal | 183 | 95.8 |
|  | Overweight | 4 | 2.1 |

### Clinical Presentation, Diagnosis and Interventions during Hospitalisation

Clinical presentation at admission included jaundice (61.8%, 118/191), inability to feed (42.4%, 81/191), difficulty in breathing (71.7%, 137/191), hypothermia (16.8%, 32/191) and seizures (7.9%, 15/191). RDS was diagnosed in 70.2% (134/191), Sepsis (49.2%, 94/191), Perinatal Asphyxia 20.9% (40/191) at admission. Thirty-three (17.3%) had received inotropes, 67 (35.1%) received surfactant, 104 (54.4%) received citrate and 3 (1.6%) were intubated and connected to ventilators.

### Characteristics of Underweight Infants

There was a significant difference in the length of hospital stay between infants who were underweight and those thriving, p=0.039. Those who were underweight had stayed longer (18.4 days, SD 11.2) in the hospital compared to those who were thriving (15.2 days, sd 10.4s). Likewise, the median hospital stay for neonates, who had seizures (12, 8.2%) was significantly longer (21days [14, 28]) than those who did not have seizures (14days [7, 21]), p=0.029.

Overall median number of subnormal neurodevelopmental domains was 1 (IQR 1, 2). The most common subnormal neurodevelopmental domains were movement (143, 74.9%) and the Posture/Tone domain (76, 39.8%). There was no significant difference in the total number or type of subnormal neurodevelopmental domain between the underweight and thriving infants, p>0.05.

**Table 2.** Significant Characteristics of Underweight Infants.

|  |  |  | Current Weight Percentile |  | Total |
|  |  |  | <2 percentile | ≥2 percentile |  |
|---|---|---|---|---|---|
| Birthweight-for-gestational age | Small | Chi =49.66<br>P<0.001 | 69 (76.7%) | 21 (23.3%) | 90 |
|  | Appropriate |  | 26 (30.6%) | 59 (69.4%) | 85 |
|  | Large |  | 1 (6.7%) | 14 (93.3%) | 15 |
| HC at 6weeks | Slow growth | Chi = 13.75, P<0.001<br>OR 10.48; 95% CI (2.36, 46.57) | 18 (90.0%) | 2 (10.0%) | 20 |
|  | Appropriate |  | 79 (46.2%) | 92 (53.8%) | 171 |
| LT at 6weeks | Stunted | Chi = 56.55, P<0.001<br>OR 15.32; 95% CI (6.88, 34.08) | 60 (87.0%) | 9 (13.0%) | 69 |
|  | Appropriate |  | 37 (30.3%) | 85 (69.7%) | 122 |
| Seizure during hospital stay | Yes | Chi = 5.56, P=0.018,<br>OR 4.28; 95% CI (1.17, 15.70) | 12 (80.0%) | 3 (20.0%) | 15 |
|  | No |  | 85 (48.3%) | 91 (51.7%) | 176 |
| Mom’s HIV status | Yes | Chi = 2.93, P=0.087,<br>OR 1.91; 95% CI (0.90, 4.05) | 23 (63.9%) | 13 (36.1%) | 36 |
|  | No |  | 74 (48.1%) | 80 (51.9%) | 154 |

After a multivariate logistic regression analysis, the current infant length, followed by the birthweight-for-gestational age status were the strongest factor associated with post-discharge underweight status. Stunted infants post-discharge were 13.16 times (95% CI 4.85, 35.71) more likely to be underweight compared to those who were not stunted. Likewise, among these infants, those who were born SGA (p<0.001; OR 100; 95% CI 7.46, 1000) and AGA (p=0.024; OR 20; 95% CI 1.48, 250) were more likely to be underweight at 6 weeks post-discharge compared to those who were born LGA.

### Significant Characteristics of SGA, AGA and LGA Neonates

The duration of hospital stay was significantly longer (p=0.010) with the LGA babies (21days [14, 21]), compared to the other groups of babies (SGA [14days; IQR 14, 21] and AGA [14days; IQR 7, 21]). A higher percentage (6.7%) of the LGAs were overweight and none was wasted at 6 weeks post-discharge. A higher percentage of the LGA babies also had suboptimal orientation and behavioral scores (26.7%), compared to 4.7% and 8.0% for the AGAs and SGAs, respectively.

The AGAs were the most likely to develop jaundice (72.9%, p=0.018; OR 1.80; 95% CI 0.58, 5.61) during hospitalization and to remain exclusively breastfed at 6 weeks post-discharge (prevalence of AGA EBF was 82%; p=0.028; OR 1.70; 95% CI 0.48, 6.06). Overweight AGAs were 2.4% and 1.2% were wasted. The AGAs also had the highest percentage of babies with optimal orientation/behavioral score (95.3%; p=0.006; OR 9.82; 95% CI 1.94, 49.81) compared to 73.3% and 92.0.0% for the LGAs and SGAs, respectively.

The SGA babies were the most likely to be stunted (52.2%; p<0.001; OR 4.37; 95% CI 1.15, 16.67), have slow head circumference growth (16.7%; p=0.032; OR 2.80; 95% CI 0.34, 22.73) and wasted (3.3%), compared to the AGA and LGA. Only 1.1% were overweight in this group. However, the SGAs performed better on the orientation and behavior score (p=0.038; OR 4.31; 95% CI 1.09, 17.14) than the LGAs. The SGAs were the least likely to be exclusively breastfed (EBF) at 6 weeks post-discharge (prevalence of SGA EBF was 64%; p=0.028; OR 0.66; 95% CI 0.19, 2.24). The SGAs (33.3%) were mostly fed on mixed feed comprising of breastmilk and infant formula. Though maternal chronic medical condition had no significant association, a higher percentage of the SGAs (27.8%) were born to mothers who had chronic medical conditions, compared to the AGAs (24.7%) and LGAs (20.0%). Likewise, a higher percentage of the SGA (10%, 9/90) fitted compared to the AGA (5.9%, 5/85) and the LGA (6.7%, 1/15) infants, p=0.591.

## Discussion

The findings indicate that growth faltering was common among infants attending the six-week post-discharge clinic. Half of the infants were underweight (50.8%), over one-third were stunted (36.1%), and 10.5% had slow head-circumference growth. Wasting was uncommon (2.1%). This pattern indicates that impaired weight gain and linear growth were greater concerns than acute wasting at this follow-up. It may also reflect a longstanding problem that likely began in utero and has substantially affected physical growth and brain development.

### Infant Growth, Birth-size and Exclusive Breastfeeding

Although 73.3% of infants were exclusively breastfed, the persistence of substantial growth faltering indicates that breastfeeding status alone may not capture the adequacy of feeding, milk transfer, or the effects of illness and neonatal risk. Ogah et al. (2024)^23^ reported a much lower 6-week postnatal underweight rate in a study done in Rwanda at 3.1%, but the exclusive breastfeeding rate was much higher at 99.4%.

Birth size was strongly associated with post-discharge growth. Infants born SGA had the highest prevalence of stunting (52.2%) and underweight (76.7%) and were also more likely to have slow head-circumference growth and wasting than the AGA or LGA infants. The reported association between SGA and postnatal underweight was especially strong (OR 45.45; 95% CI 5.71– 333.33), while the association with stunting was also statistically significant (OR 4.37; 95% CI 1.15–16.67). These findings in this current study were higher than those reported by Abdallah et al (2021)^24^ at the SCBU Mulago Hospital, Uganda, East Africa, where he followed up 164 discharged preterm VLBW infants for 3 months and observed weight failure of 38.7% and slow head growth of 36.9%. A lower proportion of infants in this current study had slow head growth compared to the Mulago study (10.5% vs 36.9%). However, both studies agree that growth failure was more pronounced in the SGA-born infants. SGA rate in this Mulago study was 54% higher than the 47.1% in the current study and the 20.9% in the Rwanda study cited earlier. The exclusive breastfeeding rate in the Uganda study at 3 months postnatal was 96.4%. The reason for these disparity in prevalences could be in the method of growth calculation. This current study used the PediTool Fenton 2025 growth calculator, while the Uganda study used the Intergrowth online tool. Also, it is clear that the very high exclusive breastfeeding rate in the 2 East African studies may have contributed significantly to their lower postnatal underweight rate compared to this current study. There is the possibility that infants who experienced restricted fetal growth enter post-discharge life with reduced nutritional reserves or persistent growth constraints. The wide confidence intervals, particularly for underweight and head growth, indicate uncertainty in the estimated strength of these associations and warrant cautious interpretation.

SGA infants were less likely to be exclusively breastfed at six weeks than the other birth-size groups, with an EBF prevalence of 64%. Freja et al. (2023)^2^ □ also supported the findings of the current study in a nationwide cohort of 106,670 infants in Denmark, a high-income country. They found that SGA (2.2%) was associated with lower adjusted odds of exclusive breastfeeding at one month (adjusted OR 0.84; 95% CI 0.77–0.92). This may contribute to, or reflect, feeding difficulties and increased care needs among smaller infants; however, the cross-sectional results cannot establish the direction or cause of the relationship. Feeding assessment should therefore consider breastfeeding frequency and effectiveness, infant transfer of milk, and the need for individualized nutritional support, rather than relying on EBF status alone. In the current study, most SGAs (33.3%) received a combination of breast milk and infant formula, possibly to increase the caloric content of breast milk and support growth in this group of infants.

### Infant Growth and Maternal Chronic Medical Condition

Chronic maternal illness was reported in 25.7% of mothers, predominantly hypertension, and maternal HIV prevalence was 18.9%. Though maternal chronic medical condition had no significant association, a higher percentage of the SGAs (27.8%) were born to mothers who had chronic medical conditions, including HIV, compared to the AGAs (24.7%) and LGAs (20.0%). Although 63.9% of underweight infants had HIV-positive mothers, this association did not reach statistical significance (p=0.087); it should be viewed as a possible signal for further study rather than evidence of an established relationship. Ndirangu et al (2012)^26^, before the adoption of ARV in rural South Africa, observed 2368 live births; the maternal HIV rate was 50.2% then and was significantly associated with SGA birth. Lu et al (2024)^27^ in a Systematic Review and Meta-analysis of 15 studies with 41,446 infants, concluded that gestational diabetes, gestational hypertension, and preeclampsia, are associated with SGA birth.

### Infant Growth, Seizures and Length of Hospital Stay

Several clinical characteristics were significantly associated with the underweight infant. A higher proportion of underweight infants had experienced seizures during hospitalization (80%), and had a longer mean hospital stay (18.4 days). Infants who experienced seizures had a significantly longer median hospital stay than those without seizures (21 days; IQR: 14–28 vs. 14 days; IQR: 7–21). Similar findings were reported by Mwaniki et al. (2010) in rural Kenya^28^. These patterns may indicate more severe neonatal illness or complications that affect feeding, energy requirements, and subsequent growth. Presence of seizures and slow head growth mandates that head circumference measurement should be routinely measured soon after birth (as soon as normal head swellings subside) and in the clinic. The current practice in the clinic, as evidenced by the under 5 child health card omits head circumference and length measurements. The results support close growth monitoring for infants with complicated neonatal courses, including those with seizures or prolonged hospitalization.

### Place and Mode of Delivery

The study population also had important maternal and perinatal characteristics. Caesarean delivery accounted for 57.6% of births, which was higher than that documented in the Rwanda study by Ogah et al. (2023)^29^ at 38.8% in a rural district hospital. The Caesarean delivery rate in the present study was substantially higher than rates previously reported in this country and at several other tertiary hospitals in sub-Saharan Africa, where rates ranged from 11.3% to 64%.^30^ The small number of home deliveries (four), all among AGA infants, is too limited to support meaningful comparisons by place of delivery.

### Neurodevelopmental Delay

The finding that a greater proportion of LGA infants had suboptimal orientation and behavioral scores (26.7%) than AGA (4.7%) or SGA infants (8.0%) p=0.007, is notable. This neurodevelopmental delay may be associated with the longer hospital stays experienced by LGA infants compared with their counterparts. This interpretation is consistent with a review by Lehner et al. (2015)^31^, which reported abnormal neurodevelopment among toddlers who had had prolonged NICU stays (≥30 days). These findings may reflect the complications and interventions more commonly encountered by LGA infants, including hypoglycemia resulting from hyperinsulinism. It suggests that developmental surveillance should not be restricted to SGA infants: infants across birth-size categories may require assessment, particularly when clinical history or examination raises concern.

## Limitations and Strength

Because assessment occurred at a single point six weeks after discharge, the findings describe early post-discharge status but cannot establish longer-term growth or neurodevelopmental outcomes or causal relationships. In addition, the wide confidence intervals indicate that some estimates are imprecise; larger studies with repeated follow-up would help clarify trajectories and the factors most strongly associated with them.

The study was conducted in a single center, which may affect generalizability. Nevertheless, it provides valuable local evidence in a context where data are scarce, decision-making is often hampered by lack of diagnostic resources and neonatal post-discharge follow up system is weak.

## Conclusion

Overall, the results identify SGA birth and a complicated neonatal course as important markers for closer post-discharge follow-up. The high prevalence of underweight and stunting supports strengthening post-discharge services through routine measurement of weight, length, and head circumference, coupled with feeding assessment and timely referral when growth faltering is detected. Growth faltering was common among SGA NICU graduates at six weeks after discharge, particularly underweight and stunting. Infants born small for gestational age had the greatest burden of adverse growth outcomes and were less likely to be exclusively breastfed. Seizures during hospitalization and longer hospital stays were also associated with underweight, highlighting the importance of considering neonatal illness when planning follow-up. Suboptimal orientation and behavioral scores were observed among infants across all birth-size categories, underscoring the need for developmental surveillance beyond the SGA infants and the immediate neonatal period. Because this study assessed infants at one follow-up point, further longitudinal research is needed to determine growth and developmental trajectories and the factors influencing longer-term outcomes.

## Data Availability

All data produced in the present study are available upon reasonable request to the authors

## Authors Contributions

Dr Ogah Adenike Oluwakemi: Corresponding Author; Served as Supervisor for the MMED dissertation thesis, wrote the original draft, reviewed, edited, performed formal analysis and finalized the document. Dr Bupe Mulenga conceptualized the topic, developed the proposal under guidance and assisted in manuscript review and editing.

## Acknowledgements

The authors are extremely grateful to the participants involved in this study and the NICU staff of the UTH-WNH for their immense contributions to this study.

